# Longitudinal Natural History of Cardiomyopathy and Genotype-Stratified Efficacy of Cardioprotective Therapy in Becker Muscular Dystrophy

**DOI:** 10.64898/2026.12.15.26370596

**Authors:** Akinori Nakamura, Koichi Kimura, Tsuyoshi Matsumura, Madoka Mori-Yoshimura, Akiko Wakisaka, Michinori Funato, Hiroyuki Awano, Satoshi Kuru, Kazuma Sugie, Michio Kobayashi, Tatsuya Fujii, Yasuhiro Takeshima, Daigo Miyazaki, Katsuhisa Ogata, Takuhisa Tamura, Eri Takeshita, Hiroto Takada, Hajime Arahata, Toshiaki Takahashi, Keiko Ishigaki, Tatsuharu Sato, Ryosuke Bo, Hiroyuki Morita, Hirofumi Komaki

**Author notes:** Deceased (Madoka Mori-Yoshimura). **Corresponding Author:** Akinori Nakamura, MD, PhD. Department of Neurology, NHO Matsumoto Medical Center, 2-20-30 Murai-machi, Matsumoto 399-8701, Japan.

## Abstract

**BACKGROUND:** Dilated cardiomyopathy is the primary cause of premature death in Becker muscular dystrophy (BMD). Long-term durability of cardioprotective therapy and genotype-specific remodeling trajectories across in-frame *DMD* deletions remain unestablished.

**METHODS:** In a Japanese nationwide cohort of 110 male BMD patients followed up to 25 years (treated with ACE inhibitors, ARBs, and/or beta-blockers, n=61; untreated natural history, n=49), serial echocardiograms were evaluated. Annual percent changes from baseline in left ventricular ejection fraction (LVEF) and end-diastolic diameter (LVDd) were analyzed using linear mixed-effects models adjusting for baseline age across five genetic groups: exon 45–47del, exon 45–48del, exon 45–49del, exon 45–53del, and Other/Minor mutations.

**RESULTS:** Untreated patients exhibited progressive functional decline (LVEF slope: β=–1.45%/year; 5-year change: –14.3%) and enlargement (LVDd slope: β=+0.52%/year; 5-year dilation: +11.8%). Cardioprotective therapy arrested functional decline, stabilizing LVEF change (β=–0.18%/year, p=0.597) and LVDd remodeling (β=–0.22%/year, p=0.239), with therapeutic divergence emerging by Year 1 (p<0.05).

Genotype stratification revealed divergent remodeling patterns. Patients with exon 45–48del presented with the lowest baseline LVEF (46.2%) and largest LVDd (53.0 mm) but achieved remodeling arrest under therapy (LVDd slope: β=–0.36%/year [95% CI: –1.75 to +1.03], p=0.612). Conversely, patients with exon 45–47del exhibited persistent LV dilation under therapy (β=+1.84%/year [95% CI: +0.85 to +2.83], p<0.001) and functional deterioration (β=–2.05%/year [95%CI: -3.99 to -0.11], p<0.05), independent of drug regimens or dosages. Exon 45–49del and 45–53del maintained stable long-term cardiac parameters.

**CONCLUSIONS:** Cardioprotective therapy provides durable functional stabilization and suppresses adverse remodeling in BMD from Year 1. Exon 45–48del represents an early-onset, highly treatment-responsive subtype, whereas exon 45–47del represents a persistent remodeling subtype requiring intensified surveillance and multidrug regimens beyond the current neurohormonal blockade. Genotype-guided stratification is essential for precision cardiovascular management.

**Clinical Perspective:** *What Is New?:*

- In a nationwide longitudinal cohort of 110 patients with Becker muscular dystrophy (BMD) followed for up to 25 years, cardioprotective therapy (ACE inhibitors, ARBs, and/or beta-blockers) conferred durable, long-term suppression of progressive LV dilation and functional decline.
- Significant divergence between treated and untreated trajectories occurred within the first 12 months of therapy and persisted over 5 to 25 years.
- Genotype-stratified linear mixed modeling identified a fundamental divergence in LV remodeling: while exon 45–48del responded with complete remodeling arrest, exon 45–47del exhibited ongoing, statistically significant LV dilation (*β* = +1.84%/year, *p* < 0.001) and functional deterioration, independent of medication intensity and dosages.

*What Are the Clinical Implications?:*

- Early initiation of cardioprotective therapy prior to manifest LVEF decline (< 50%) is strongly supported, given that therapeutic divergence emerges as early as Year 1.
- Skeletal muscle severity does not predict myocardial fate: patients with exon 45–48del (mild skeletal phenotype) require early cardiac screening due to early-onset myocardial vulnerability, whereas those with exon 45–47del warrant close surveillance for progressive eccentric remodeling.
- For patients with exon 45–47del, standard dual neurohormonal therapy may be insufficient; proactive intensification with mineralocorticoid receptor antagonists (MRAs), ARNI, or SGLT2 inhibitors should be investigated to halt structural LV enlargement.

## Introduction

Becker muscular dystrophy (BMD) is an X-linked recessive muscular disorder caused by in-frame mutations in the *DMD* gene that allow the expression of a truncated, partially functional dystrophin protein.**^1,2^**. In contrast to Duchenne muscular dystrophy (DMD), in which out-of-frame mutations cause total dystrophin deficiency and lethal respiratory failure in early adulthood, BMD exhibits a milder and more heterogeneous skeletal phenotype. Consequently, with prolonged survival into late adulthood, dilated cardiomyopathy and progressive heart failure have emerged as the leading cause of morbidity and mortality in BMD.**^3–5^**

Recent therapeutic paradigms in muscular dystrophies, largely established in DMD, emphasize the critical importance of early cardioprotective interventions with angiotensin-converting enzyme (ACE) inhibitors, angiotensin II receptor blockers (ARBs), and beta-blockers prior to the overt manifestation of left ventricular (LV) dysfunction.**^6,7^** Concurrently, cardiovascular magnetic resonance (CMR) imaging with late gadolinium enhancement (LGE) and T1 mapping has demonstrated that subclinical myocardial fibrosis develops long before a detectable decline in LV ejection fraction (LVEF) occurs.**^8,9^** Translating these proactive management strategies directly to BMD, however, has been confounded by marked intra- and inter-individual phenotypic heterogeneity, wherein skeletal muscle strength and ambulatory status do not reliably correlate with the onset or severity of myocardial degeneration.**^10-12^** Patients with remarkably preserved ambulation often develop fulminant dilated cardiomyopathy, whereas wheelchair-bound individuals may maintain stable cardiac parameters.**^10,13^**

To capture long-term cardiac trajectories in this rare disease, the Muscular Dystrophy Clinical Research Network (MDCTN) in Japan, comprising specialized medical centers supported by the Japan Agency for Medical Research and Development (AMED), established a comprehensive nationwide registry.**^10,11^** Despite these registry efforts, three fundamental challenges persist in clinical practice:

1. Long-term longitudinal evidence quantifying the multi-year efficacy of neurohumoral blockade in arresting progressive LV remodeling across large, well-defined BMD cohorts remains scarce.**^12,14^**
2. Conventional adult cardiological criteria (e.g., waiting for LVDd > 55 mm or overt heart failure symptoms) are clinically inadequate for BMD patients, whose sedentary lifestyle resulting from motor impairment paradoxically masks the clinical signs of early heart failure.**^13,15^**
3. Although structural modeling of the dystrophin rod domain—distinguishing in-frame deletions that form intact hybrid spectrin-like repeats from those resulting in fractional repeats—provides a biological framework for skeletal muscle severity,**^16,17^** cardiac vulnerability appears to uncouple from these skeletal structural models.**^10,18^** Genotype-stratified longitudinal risk modeling in sizable patient cohorts has not been established.

To address these knowledge gaps, the present study evaluated a well-characterized cohort of 110 BMD patients followed longitudinally for up to 25 years. Utilizing linear mixed-effects models (LMM) adjusting for age-dependent confounding, our objectives were: (1) to delineate the longitudinal natural history of LV functional decline and remodeling in untreated patients, (2) to quantify the multi-year therapeutic efficacy of cardioprotective regimens in preserving LV function and halting structural remodeling, and (3) to establish genotype-specific risk trajectories across distinct in-frame deletion mutations to inform precision cardiovascular management.

## Methods

### Study Population and Design

This longitudinal observational study evaluated male patients with clinically and molecularly confirmed BMD registered within the nationwide MDCTN consortium.**^10,11^** A total of 110 BMD patients who underwent serial transthoracic echocardiographic assessments were included in the analytical cohort. Patients were categorized into two cohorts based on their cardioprotective treatment status:

Patients were classified according to cardioprotective therapeutic status:

- **Untreated Cohort (*n* = 49):** Evaluated across their natural history period prior to the initiation of cardioprotective medications, serving as the natural history comparator.
- **Treated Cohort (*n* = 61):** Patients receiving continuous cardioprotective therapy (ACE inhibitors, ARBs, and/or beta-blockers), with baseline (*T*_0_) defined as the date of treatment initiation.

The study protocol conformed to the ethical guidelines of the 1975 Declaration of Helsinki and ethical standards for medical and health research involving human subjects in Japan. The registry protocol was approved by the Central Research Ethics Committee of the National Center of Neurology and Psychiatry (NCNP) and institutional review boards of all participating institutions.**^10,11^** Written informed consent (or institutional review board–approved opt-out consent) was obtained from all patients or their legal representatives. This study was reported in accordance with the STROBE statement and the RECORD extension.

### Echocardiographic Assessment

Transthoracic echocardiography was performed according to American Society of Echocardiography (ASE) guidelines.**^19^** LVEF (%) was quantified using the Teichholz method in the parasternal long-axis view or modified Simpson’s method in the apical 4-chamber and 2-chamber views. LVDd (mm) was measured in the parasternal long-axis view at end-diastole.

To standardize for inter-individual baseline geometric differences, primary longitudinal endpoints were defined as percent changes from baseline (*T*_0_):

- LVEF Change Rate (%) = [(LVEF_t_ –LVEF_0_) / LVEF_0_] × 100
- LVDd Change Rate (%) = [(LVDd_t_ –LVDd_0_) / LVDd_0_] × 100

where LVEF_0_ and LVDd_0_ represent baseline values at T_0_, and *t* denotes follow-up duration in years.

### Genotype Classification

Patients were categorized into five genetic categories based on multiplex ligation-dependent probe amplification (MLPA) and genomic sequencing:

1. exon 45–47del (*n* = 13)
2. exon 45–48del (*n* = 12)
3. exon 45–49del (*n* = 6)
4. exon 45–53del (*n* = 5)
5. Other / Minor Mutations (*n* = 25; encompassing point mutations, duplications, rare deletion variants, and multi-exon deletions such as exon 45–55del [n = 2], serving as the clinical background comparator)

### Statistical Analysis

Continuous baseline variables are expressed as mean ± standard deviation (SD), median (interquartile range [Q1, Q3]), and range (min–max). Baseline comparisons between treated and untreated groups were conducted using Welch’s two-sample *t*-test. Baseline cross-genotype comparisons were evaluated using one-way analysis of variance (ANOVA) or the Kruskal–Wallis test.

To analyze non-equidistant longitudinal data with variable follow-up durations and missing entries, Linear Mixed-Effects Models (LMM) with subject-specific random intercepts were implemented:

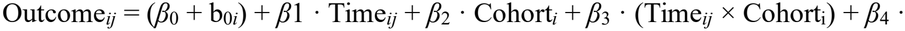

Baseline Age*_i_* + ε*_ij_*

where Outcome*_ij_* represents the percent change in LVEF or LVDd for patient *i* at visit *j*, b_0*i*_ is the random intercept for patient *i*, Time*_ij_* is follow-up years, and Baseline Age*_i_* is fixed as an essential covariate to adjust for age-dependent confounding.

To evaluate genotype-specific divergence without imposing an arbitrary reference baseline, estimated marginal slopes (annual change rate β with 95% confidence intervals [CI]) were computed for each genotype group, and their statistical divergence from the zero-threshold (0.0%/year, reflecting complete disease stabilization) was evaluated. Overall heterogeneity of trajectory slopes across all five genetic categories was assessed using Type III tests of fixed effects for the Genotype × Time interaction term. Two-sided *p*-values < 0.05 were considered statistically significant. Analyses were conducted using Python 3.10 (statsmodels v0.14.0, scipy v1.11.0) and R 4.3.1 (lme4).

### Assessment of Confounding by Medication Intensity and Dosages

To ascertain whether genotype-divergent remodeling trajectories were confounded by treatment intensity or dosing differences, a sensitivity analysis was performed on a well-characterized subset of treated patients with granular prescription records (n = 35, representing 159 cumulative follow-up visits). Categorical prescription rates (beta-blocker usage, RAS inhibitor usage, and dual neurohormonal blockade) and vital signs (resting heart rate) were compared across genotypes using Fisher’s exact test and two-sample t-tests, respectively. Specific daily dosages (e.g., carvedilol and enalapril) were systematically reviewed.

## Results

### Baseline Characteristics and Treatment Initiation Profile

Baseline demographic and echocardiographic characteristics at *T*_0_ are summarized in Table 1.

**Table 1.** Baseline Demographics and Echocardiographic Parameters at *T*_0_.

| **Parameter** | **Untreated Cohort (*n* = 49)** | **Treated Cohort (*n* = 61)** | *p* - value |
|---|---|---|---|
| **Age at *T*<sub>0</sub> (years)** |  |  | 0.040* |
| Mean ± SD | 28.4 ± 15.6 | 34.6 ± 15.3 |  |
| Median (Q1, Q3) | 27.0 (13.0, 42.0) | 35.0 (20.0, 48.0) |  |
| Range | 5.0 – 63.0 | 9.0 – 65.0 |  |
| **LVEF (%)** |  |  | 0.110 |
| Mean ± SD | 56.3 ± 13.3 | 52.1 ± 13.2 |  |
| Median (Q1, Q3) | 57.0 (51.0, 64.0) | 55.0 (45.0, 61.0) |  |
| Range | 22.0 – 81.0 | 18.0 – 72.0 |  |
| **LVDd (mm)** |  |  | 0.353 |
| Mean ± SD | 47.1 ± 7.1 | 48.4 ± 7.6 |  |
| Median (Q1, Q3) | 47.0 (42.0, 52.0) | 47.0 (43.0, 51.8) |  |
| Range | 27.0 – 62.0 | 36.0 – 80.0 |  |

\**p*-values calculated via Welch's two-sample *t*-test.

At *T*_0_, patients in the treated cohort (*n* = 61) were significantly older than untreated patients (*n* = 49) (34.6 ± 15.3 vs. 28.4 ± 15.6 years, *p* = 0.040) and exhibited a non-significant trend toward lower baseline LVEF (52.1 ± 13.2 vs. 56.3 ± 13.3%, *p* = 0.110). Baseline LVDd was comparable between groups (48.4 ± 7.6 mm vs. 47.1 ± 7.1 mm, *p* = 0.353). These findings reflect real-world clinical practice, wherein cardioprotective therapy was historically initiated in older individuals or upon the initial detection of functional decline, justifying the inclusion of baseline age as a fixed covariate in all longitudinal modeling.

### Overall Longitudinal Efficacy of Cardioprotective Therapy

Longitudinal changes over 5 years of follow-up demonstrated marked therapeutic divergence between treated and untreated cohorts (Figure 1, Table 2).

**Figure 1.**
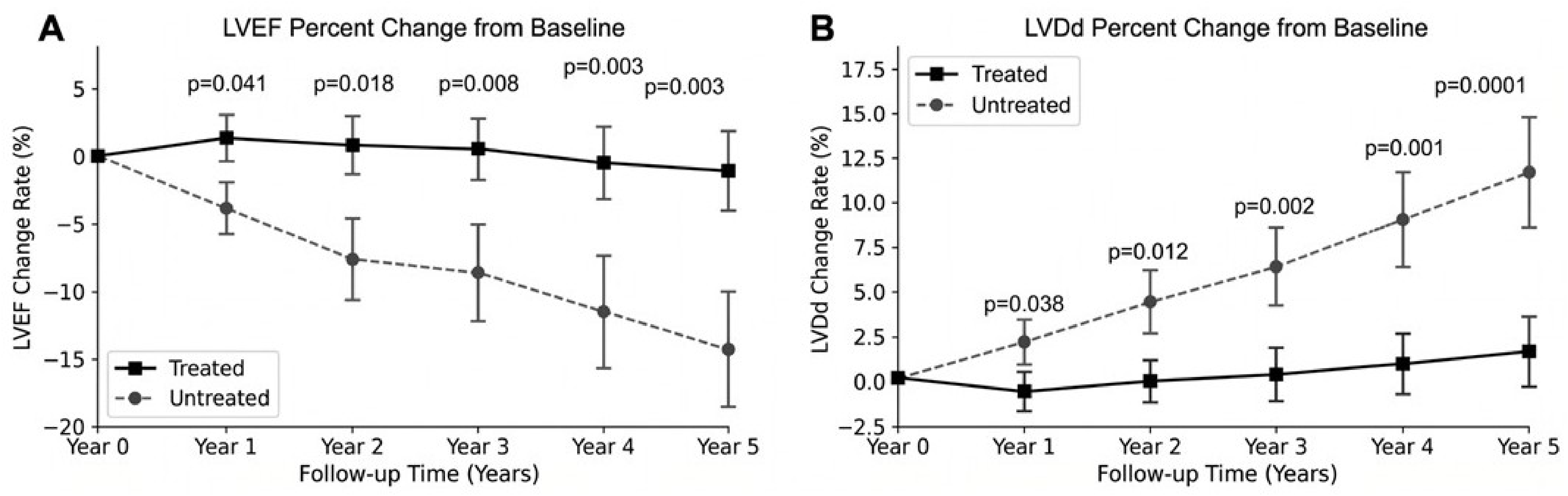
Longitudinal cardiac outcomes and therapeutic efficacy over 5 years. (**A**) Longitudinal percent change from baseline in left ventricular ejection fraction (LVEF) over a 5-year follow-up period in untreated (brown circles, *n* = 49) and cardioprotective therapy–treated (green squares, *n* = 61) cohorts of patients with Becker muscular dystrophy. (**B**) Longitudinal percent change from baseline in left ventricular end-diastolic diameter (LVDd) over 5 years. Data points and error bars represent mean values and 95% confidence intervals (CIs). P-values at each annual time point evaluate between-group differences (untreated vs. treated cohorts) derived from linear mixed-effects models adjusting for baseline age. Sample sizes at each annual follow-up time point are presented along the horizontal axes. Complete sample sizes by year (Untreated / Treated): Year 0 (49/61), Year 1 (48/55), Year 2 (47/48), Year 3 (46/45), Year 4 (45/43), and Year 5 (45/42).

**Table 2.**
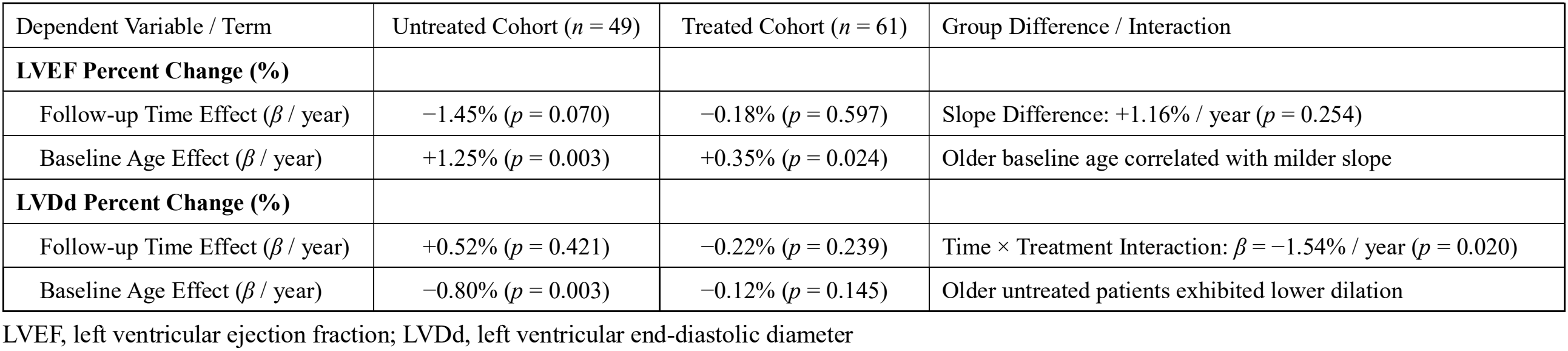
Linear Mixed-Effects Model Estimates for Overall LVEF and LVDd Longitudinal Changes.

#### 1. LVEF Trajectory (Progressive Dysfunction)

Untreated patients exhibited progressive natural history decline in LVEF (*β* = – 1.45%/year, *p* = 0.070), reaching a mean percent change of –14.3% at Year 5. In contrast, cardioprotective therapy arrested functional decline (*β* = –0.18%/year, *p* = 0.597; 5-year change: –1.1%). Between-group differences emerged as early as Year 1 (+1.3% vs. –3.8%, *p* = 0.041) and widened progressively through Year 5 (–1.1% vs. – 14.2%, *p* = 0.003) (Figure 1A).

#### 2. LVDd Trajectory (Progressive Remodeling)

Untreated patients demonstrated relentless adverse remodeling, with LVDd dilating by +11.8% at Year 5 (*β* = +0.52%/year, *p* = 0.421). Cardioprotective therapy suppressed LV dilation (*β* = –0.22%/year, *p* = 0.239). LMM interaction analysis confirmed a significant treatment effect suppressing LVDd dilatation rate over time (Time × Treatment interaction: *β* = –1.54%/year, *p* = 0.020). Significant suppression of LV dilation was established by Year 1 (*p* = 0.038) and persisted through Year 5 (*p* = 0.0001) (Figure 1B).

### Genotype-Stratified Baseline Characteristics

Baseline cardiac function stratified by deletion mutations revealed distinct pre-treatment profiles (Table 3).

**Table 3.** Genotype-Stratified Baseline Cardiac Parameters in the Treated Cohort (*n* = 61)

| Genetic Subtype | Patients (*n*) | Age at *T*<sub>0</sub> (years) | Baseline LVEF (%) | Baseline LVDd (mm) |
|---|---|---|---|---|
| **exon 45–47del** | 13 | 37.3 ± 17.2 | 54.1 ± 13.8 | 47.3 ± 6.2 |
| **exon 45–48del** | 12 | 36.0 ± 11.7 | 46.2 ± 12.9 | 53.0 ± 7.6 |
| **exon 45–49del** | 6 | 38.0 ± 10.6 | 64.1 ± 8.3 | 45.9 ± 8.3 |
| **exon 45–53del** | 5 | 37.4 ± 13.6 | 54.6 ± 9.5 | 47.1 ± 5.4 |
| **Other / Minor** | 25 | 31.2 ± 17.3 | 50.5 ± 13.4 | 47.7 ± 8.2 |
| **ANOVA *p*-value** | – | *p* = 0.812 | *p* = 0.034 | *p* = 0.230 |

Note: The Other / Minor mutations group serves as the clinical background comparator and encompasses duplications, point mutations, and rare or multi-exon deletions, including cases harboring exon 45–55del (*n* = 2). LVEF, left ventricular ejection fraction; LVDd, left ventricular end-diastolic diameter

In the treated cohort, patients harboring exon 45–48del demonstrated the most pronounced baseline myocardial impairment, exhibiting the lowest initial LVEF (46.2 ± 12.9%) and the largest initial LVDd (53.0 ± 7.6 mm) at treatment initiation. Conversely, patients with exon 45–49del presented with preserved baseline cardiac parameters (mean LVEF 64.1 ± 8.3%, mean LVDd 45.9 ± 8.3 mm). One-way ANOVA revealed a statistically significant cross-genotype difference in baseline LVEF (*F* = 3.81, *p* = 0.034), whereas baseline LVDd differences did not achieve statistical significance (*F* = 1.45, *p* = 0.230).

### Genotype-Stratified Longitudinal Slopes and Remodeling Risk

To evaluate therapeutic response across genotypes, annual adjusted change rates (*β* with 95% CI) were evaluated across all five groups against the zero-threshold (0.0%/year, reflecting complete disease stabilization), with overall heterogeneity across categories evaluated via Type III omnibus tests (Table 4, Figure 2).

**Figure 2.**
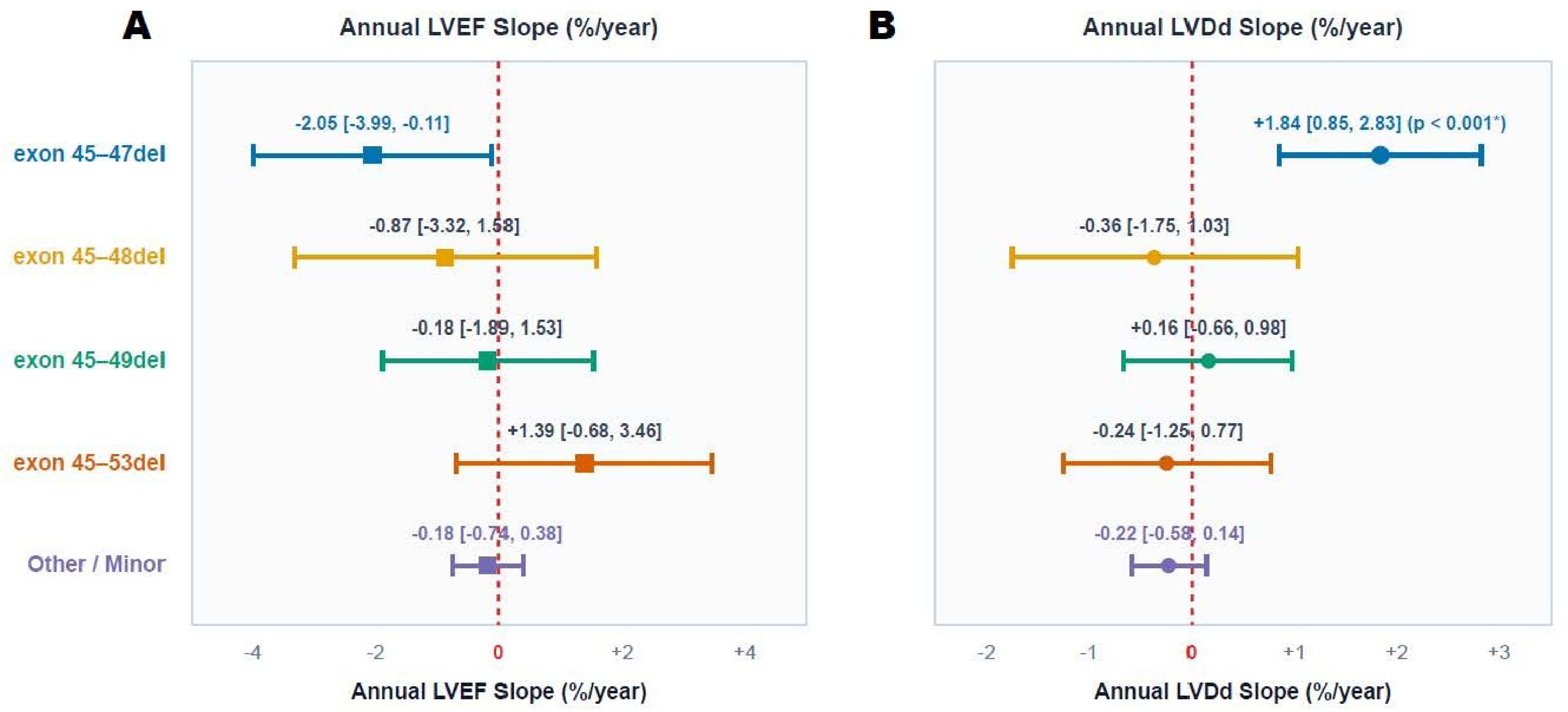
Genotype-stratified annual rates of change (LMM-estimated marginal slopes) in the treated cohort. Forest plots display adjusted annual rates of change (*β* slopes with 95% confidence intervals) derived from linear mixed-effects models adjusting for baseline age across five mutation groups: exon 45–47del (*n* = 13), exon 45–48del (*n* = 12), exon 45–49del (*n* = 6), exon 45–53del (*n* = 5), and Other/Minor (*n* = 25). (**A**) Annual rate of change in LVEF (%/year). (**B**) Annual rate of change in LVDd (%/year). The vertical dashed red lines denote the null threshold of zero annual change (0.0%/year), representing complete stabilization of cardiac function and remodeling. In Panel **B**, while four of the five genetic groups cross the zero-threshold (indicating arrest of progressive cardiac remodeling under cardioprotective therapy), only the exon 45–47del group demonstrates persistent, statistically significant LV dilation (*β* = +1.84%/year [95% CI: +0.85 to +2.83], \**p* < 0.001 vs. 0.0%/year).

**Table 4.** Genotype-Stratified Adjusted Annual Trajectory Slopes in the Treated Cohort (*n* = 61)

| Genetic Subtype | Patients (*n*) | Annual LVEF Slope<br>(*β*, 95% CI) | *p* - value<br>(vs. 0.0%/year) | Annual LVDd Slope<br>(*β*, 95% CI) | *p* - value<br>(vs. 0.0%/year) | Remodeling Status |
|---|---|---|---|---|---|---|
| **exon 45–47del** | 13 | −2.05% [–3.99, –0.11] | 0.038 | +1.84% [+0.85, +2.83] | < 0.001 | Persistent Dilation |
| **exon 45–48del** | 12 | −0.87% [–3.32, +1.58] | 0.486 | −0.36% [–1.75, +1.03] | 0.612 | Arrested (Stabilized) |
| **exon 45–49del** | 6 | –0.18% [–1.89, +1.53] | 0.835 | +0.16% [–0.66, +0.98] | 0.702 | Preserved (Stabilized) |
| **exon 45–53del** | 5 | +1.39% [–0.68, +3.46] | 0.189 | −0.24% [–1.25, +0.77] | 0.640 | Arrested (Stabilized) |
| **Other / Minor** | 25 | –0.18% [–0.74, +0.38] | 0.528 | –0.22% [–0.58, +0.14] | 0.231 | Arrested (Stabilized) |
| **Overall Genotype Effect** | – | – | 0.182<sup>†</sup> | – | < 0.001 | – |

Note: Values represent estimated marginal slopes (*β* with 95% confidence intervals) derived from linear mixed-effects models adjusting for baseline age. p-values evaluate whether the annual slope significantly differs from zero (0.0%/year, representing complete stabilization).^†^Type III test of fixed effects for the Genotype × Time interaction term across all 5 groups. Overall Genotype Effect: *p* < 0.001; LVEF, left ventricular ejection fraction; LVDd, left ventricular end-diastolic diameter; CI, confidence interval

#### 1. LVEF Trajectory Across Genotypes

Under cardioprotective therapy, annual functional slopes remained generally stable across most deletion categories, whereas patients with exon 45–47del exhibited an ongoing decline in LVEF (*β* = –2.05%/year [95% CI: –3.99 to –0.11], *p* = 0.038 vs. 0.0%/year; Figure 2A). Annual LVEF slopes were: exon 45–47del (*β* = –2.05%/year [95% CI: –3.99 to –0.11]); exon 45–48del (*β* = –0.87%/year [95% CI: –3.32 to +1.58]); exon 45–49del (*β* = –0.18%/year [95% CI: –1.89 to +1.53]); exon 45–53del (*β* = +1.39%/year [95% CI: –0.68 to +3.46]); and Other/Minor (*β* = –0.18%/year [95% CI: – 0.74 to +0.38]). Relative to Other/Minor, functional slope differences did not achieve statistical significance (*p* = 0.182 for overall interaction; Table 4).

#### 2. LVDd Remodeling Trajectory: The Exon 45–47del Paradox

LV remodeling demonstrated critical genotype divergence (Figure 2B):

- **Remodeling Stabilization:** In 4 of the 5 genotype categories (exon 45–48del, exon 45–49del, exon 45–53del, and Other/Minor), the 95% CI of the annual LVDd slope crossed the zero-threshold (0.0%/year), confirming that cardioprotective therapy successfully arrested progressive LV dilation. In particular, patients with exon 45–48del, with severe baseline dilation, exhibited robust remodeling arrest (*β* = – 0.36%/year [95% CI: –1.75 to +1.03], *p* = 0.612 vs. 0.0%/year).
- **Persistent Remodeling in exon 45–47del:** Patients with exon 45–47del represented the sole subtype failing to achieve remodeling arrest. The annual LVDd slope was exclusively positive and shifted entirely to the right of zero (*β* = +1.84%/year [95% CI: +0.85 to +2.83], p < 0.001 vs. 0.0%/year), demonstrating persistent, statistically significant LV dilation despite active treatment. Across all genetic categories, an omnibus test confirmed significant overall heterogeneity in LV remodeling slopes (Type III test for Genotype × Time interaction, *p* < 0.001), driven predominantly by the persistent and exclusive LV dilation in exon 45–47del (β = +1.84%/year [95% CI: +0.85 to +2.83], p < 0.001 vs. 0.0%/year; Table 4).

### Long-Term Model-Predicted Trajectories (0–25 Years)

To visualize population-level trajectories free from individual measurement noise across a quarter-century of follow-up, LMM-derived mean regression curves were modeled (Figure 3).

**Figure 3.**
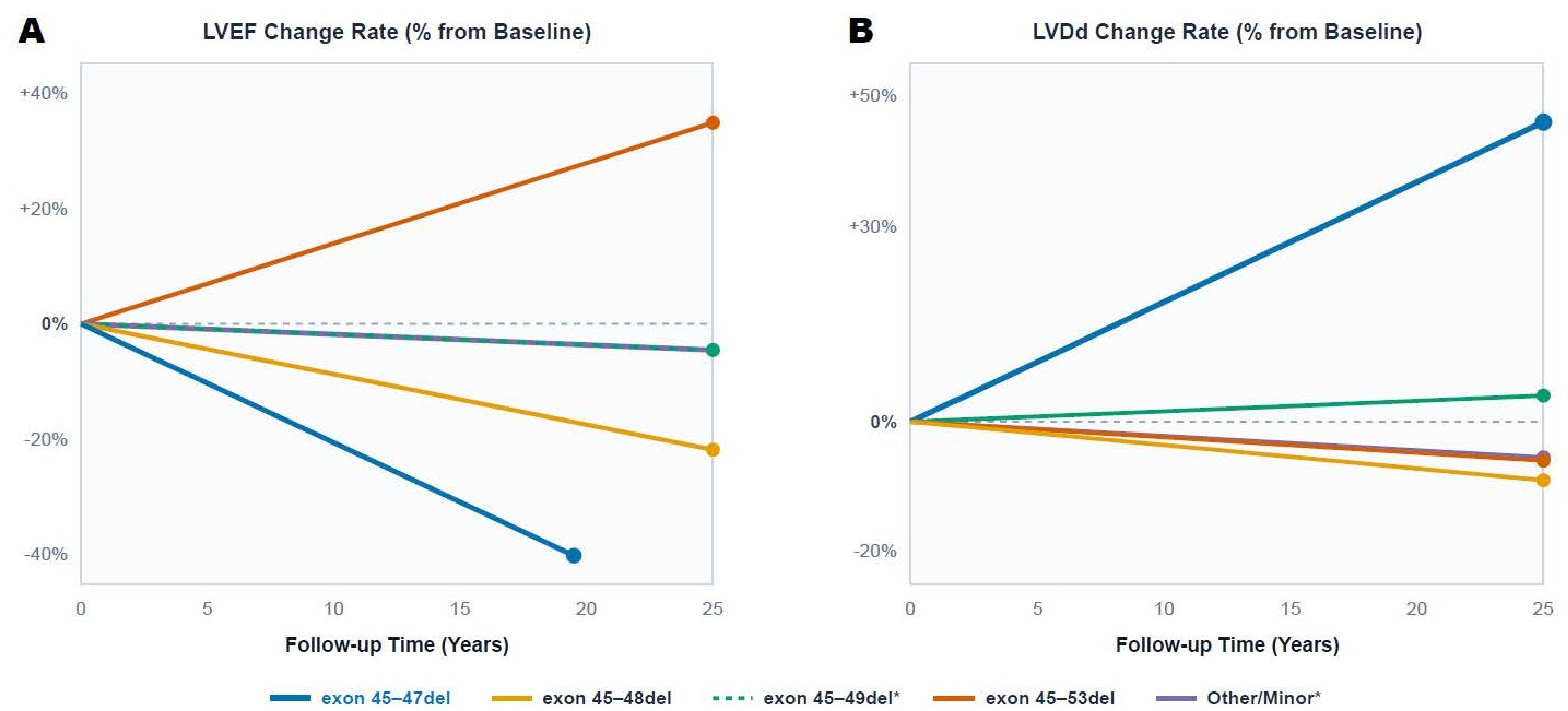
Long-term model-predicted mean cardiac trajectories across genetic subtypes in the treated cohort. Population-level mean trajectory slopes derived from linear mixed-effects models adjusting for baseline age, projecting cardiac outcomes up to 25 years after the initiation of cardioprotective therapy. (**A**) Predicted percent change from baseline in LVEF. (**B**) Predicted percent change from baseline in LVDd. Blue solid lines denote *exon 45–*47del; orange solid lines, exon 45–48del; green dashed lines, exon 45–49del; red solid lines, exon 45–53del; and purple solid lines, Other/Minor. In Panel **A**, exon 45–49del and *Other/Minor* share mathematically identical estimated trajectory slopes (*β* = – 0.18%/year) and are illustrated as a superimposed bi-color dashed/solid trajectory. In Panel B, exon 45–47del exhibits progressive geometric LV dilation over decades despite standard therapy, whereas other deletion mutations show durable suppression or stabilization of adverse cardiac remodeling.

In Panel A (LVEF change), trajectories across most groups remained clustered near the horizontal axis, confirming that pharmacological neurohormonal blockade stabilizes global inotropic competence over decades, whereas exon 45–47del followed a progressive downward trajectory.

In Panel B (LVDd change), long-term remodeling divergence was strikingly evident: while exon 45–48del (orange), exon 45–49del (green), exon 45–53del (red), and Other/Minor (purple) followed flat or slightly negative trajectories (confirming durable remodeling over 25 years), exon 45–47del (blue solid line) diverged sharply upward, projecting a +46.0% cumulative increase in LVDd by Year 25 (Figure 3B). Consistent with these model-predicted population estimates, raw individual-level trajectories demonstrated substantial between-patient variability but confirmed the persistent upward shift in LV dimensions specifically in patients harboring *exon 45–47del* (Supplemental Figure S1).

### Evaluation of Pharmacological Regimens, Dosages, and Hemodynamics Across Genotypes

To address potential treatment bias—specifically whether persistent remodeling in exon 45–47del resulted from under-treatment or dosage constraints—we systematically interrogated pharmacological profiles across genotype categories (**Supplemental Table S1**). In the detailed prescription subset (n = 35), the proportion of patients receiving beta-blockers was comparable between exon 45–47del and exon 45–48del (75.0% [6/8] vs. 87.5% [7/8], *p* = 1.000). Furthermore, the rate of dual neurohormonal blockade (concomitant RAS inhibitor plus beta-blocker) was identical between the two groups (62.5% [5/8] vs. 62.5% [5/8], *p* = 1.000). Mean daily carvedilol maintenance doses were equivalent between exon 45–47del (6.9 ± 3.9 mg/day) and exon 45–48del (7.8 ± 6.3 mg/day), and enalapril doses similarly overlapped (2.5–10 mg/day vs. 5–10 mg/day). Mean resting heart rates during follow-up showed no significant disparity (75.8 ± 17.8 vs. 69.6 ± 10.0 bpm, *p* = 0.405). These data confirm that the persistent LV dilation and trend toward LV dysfunction observed in exon 45–47del were not attributable to disparities in drug selection, dosing, or hemodynamic control.

## Discussion

### Principal Findings

In this longitudinal investigation of 110 patients with BMD evaluated over up to 25 years, we established three primary findings:

1. **Cardioprotective Efficacy:** Cardioprotective therapy provides durable, long-term functional stabilization and significantly arrests cardiac remodeling (LVDd dilatation, *p* = 0.020) over decades of follow-up.
2. **Early Intervention Timing:** Significant therapeutic divergence between treated and untreated cohort manifests within the first 12 months of initiation (*p* < 0.05), validating the necessity of early pharmacological initiation.
3. **Genotype Risk Stratification and the Skeletal-Cardiac Paradox:**

- exon 45–48del represents an early-onset, high-vulnerability phenotype characterized by marked pre-treatment dysfunction, yet exhibiting therapeutic responsiveness.
- exon 45–47del represents an ongoing LV remodeling phenotype, exhibiting persistent LVDd enlargement even under standard therapy (*p* < 0.001), necessitating intensified surveillance and multidrug regimens beyond current neurohormonal blockade.
- exon 45–49del represents a preserved phenotype likely fostered by proactive, pre-emptive cardioprotective therapy which is initiated triggered by severe skeletal muscle involvement.
- Crucially, the observed cardiac vulnerability profiles do not parallel the structural models of hybrid versus fractional spectrin-like repeats that govern skeletal muscle severity, demonstrating that dystrophin molecular mechanics function differently in cardiac versus skeletal muscle.

### Durability of Cardioprotection and Rationale for Early Timing: Overcoming the “Sedentary Mask”

In dystrophin-deficient myocardium, loss of the dystrophin-glycoprotein complex (DGC) compromises sarcolemmal integrity, rendering cardiomyocytes vulnerable to contraction-induced mechanical stress, intracellular calcium overload, and replacement fibrosis.**^3,4,20^** Without pharmacological intervention, this pathophysiological cascade leads to inevitable progressive LV dysfunction and remodeling, as demonstrated by the –14.3% LVEF decline and +11.8% LVDd dilatation observed in our untreated cohort over 5 years.

Our findings demonstrate that cardioprotective medications—primarily ACE inhibitors/ARBs and *β*-blockers—effectively interrupt this degenerative trajectory. By attenuating LV wall stress, afterload, and neurohumoral cardiotoxicity,**^6,7,21^** therapy ameliorated the decline in LVEF (*β* = –0.18%/year) and prevented structural remodeling (*β* = –0.22%/year).

Importantly, our longitudinal data provide a compelling rationale for proactive, early intervention. In standard adult cardiology, an LVDd of 55 mm is conventionally regarded as the threshold for pathological dilation, and medical therapy is seldom indicated below this dimension in the absence of overt heart failure symptoms.**^14,15^** However, our data indicate that relying on this conventional adult criterion is clinically counterproductive in BMD. BMD patients frequently lead sedentary lifestyles due to underlying motor weakness, which reduces circulatory demand and paradoxically masks early clinical signs of heart failure.**^10,13^** In these hemodynamically "underloaded" hearts, structural myocardial fibrosis can advance silently under a deceptively stable clinical appearance.**^8,9^** Given that statistically significant divergence in both LVEF and LVDd between treated and untreated cohorts manifests within the first year of observation (*p* < 0.05), initiating cardioprotective therapy at the earliest detection of functional or structural changes is essential to preserve viable myocardium.

### Genotype-Phenotype Correlations: Uncoupling of Cardiac Vulnerability from Skeletal Muscle Structural Models

In dystrophin structural biology, the molecular architecture of the central rod domain provides a biological framework for phenotypic variability in skeletal muscle.**^16,17^** Deletions that preserve the phasing of the triple-helical spectrin-like repeats generate intact "hybrid repeats" (such as exon 45–48del, where the junction of exon 44 and exon 49 restores an intact repeat unit), which confer structural stability and correlate with milder skeletal muscle involvement.**^16^** Conversely, deletions creating "fractional repeats" (such as exon 45–47del and exon 45–49del, which disrupt helical alignment and leave incomplete repeat segments) lead to reduced protein conformational stability and are classically associated with more pronounced skeletal muscle impairment.**^16,17^**

A central finding of our longitudinal study is that cardiac disease trajectories completely uncouple from this classical skeletal muscle structural paradigm:

#### 1. Exon 45–48 Deletion: Severe Cardiac Vulnerability Despite an Intact Hybrid Repeat

Despite harboring an intact hybrid repeat that confers relative skeletal muscle stability, patients with exon 45–48del presented with the most severe baseline myocardial dysfunction in our cohort (mean LVEF 46.2%, mean LVDd 53.0 mm). This striking discordance highlights fundamental differences between skeletal and cardiac muscle biomechanics. Unlike skeletal myocytes, which experience intermittent contraction and periods of rest, cardiac myocytes are subjected to continuous, lifelong hemodynamic cycles without respite. Furthermore, cardiac dystrophin plays indispensable non-mechanical roles, including the spatial localization of neuronal nitric oxide synthase (nNOS), ion channel modulation (e.g., Nav1.5), and sarcolemmal calcium homeostasis.**^4,18,22,23^** The exon 45–48del hybrid repeat appears structurally insufficient to protect against chronic contraction-induced sarcolemmal stress in the heart. Crucially, our longitudinal analysis demonstrates that once cardioprotective afterload reduction and beta-blockade are instituted, their structural remodeling slope is effectively halted (*β* = –0.36%/year, *p* = 0.612), indicating that this early-onset cardiac vulnerability is responsive to prompt treatment.

#### 2. Exon 45–47 Deletion: Persistent Geometric Remodeling Under Medical Therapy

Patients with exon 45–47del carry fractional repeats. These patients exhibited persistent, statistically significant LVDd enlargement under therapy (*β* = +1.84%/year, *p* < 0.001). This indicates that the structural instability of the fractional repeat in exon 45–47del, combined with ongoing extracellular matrix remodeling and eccentric wall stress, permits progressive LV dilation and dysfunction. Patients harboring exon 45–47del therefore represent a distinct subgroup that may require multidrug regimens beyond current neurohormonal blockade—such as mineralocorticoid receptor antagonists (MRAs; e.g., eplerenone, finerenone), angiotensin receptor-neprilysin inhibitors (ARNI; sacubitril/valsartan), or sodium-glucose cotransporter-2 (SGLT2) inhibitors—to prevent adverse structural geometry.**^24–26^**

#### 3. Exon 45–49 Deletion: Proactive Surveillance and Clinical Context

Patients with exon 45–49del also harbor a fractional repeat, which traditionally predicts skeletal muscle compromise. Paradoxically, this cohort presented with the most preserved cardiac parameters at baseline (mean LVEF 64.1%, mean LVDd 45.9 mm) and maintained stable longitudinal trajectories (*β* = +0.16%/year, *p* = 0.702). While fractional repeats in this region cause notable skeletal muscle weakness presenting in childhood, this overt skeletal phenotype typically alerts pediatric neurologists early. Consequently, these patients undergo rigorous cardiac surveillance and receive proactive, pre-emptive cardioprotection in accordance with DMD protocols—well before structural cardiomyopathy manifests. Furthermore, reduced ambulatory activity secondary to muscle weakness diminishes chronic myocardial shear stress, contributing to long-term cardiac stability. In addition, understanding these divergent cardiac trajectories is of paramount clinical importance in the modern therapeutic era, particularly as therapeutic strategies such as multi-exon skipping targeting exons 45–55—which convert out-of-frame DMD mutations into in-frame BMD-like transcripts—are actively evaluated,**^27^** necessitating comprehensive long-term cardiac surveillance across all deletion variants.

### Study Limitations

Several limitations should be considered when interpreting our findings:

- **Observational Design:** Treatment allocation was determined by attending physician discretion rather than randomized assignment, resulting in baseline age disparities between cohorts. We addressed this confounding by incorporating baseline age as a fixed covariate within our LMM framework.
- **Survivor / Selection Bias in Untreated Natural History:** Patients with severe, rapidly progressive cardiomyopathy in the untreated cohort were preferentially initiated on medical therapy, leaving milder cases in extended untreated observation. This survivorship dynamic was handled by restricting natural history comparisons primarily to the robust 5-year longitudinal window.
- **Imaging Modality:** While transthoracic echocardiography was universally accessible across all MDCTN institutions, advanced tissue characterization via CMR late gadolinium enhancement (LGE) and T1 mapping**^8,9,28^** was not systematically available across the retrospective observation window and should be incorporated into future prospective studies.
- **Pharmacological Regimens and Dosing Constraints:** In a multi-center observational registry, medication choices, titration trajectories, and target dosages were inevitably determined by attending physicians rather than a standardized prospective escalation protocol. Individual hemodynamic factors could theoretically have influenced achieved doses. Nevertheless, our sensitivity analysis in the detailed prescription subset confirmed comparable rates of neurohormonal blockade and similar maintenance dosages across major genotypes, indicating that the observed differences in structural remodeling were not predominantly driven by treatment disparities.

## Conclusions

Cardioprotective therapy provides robust, long-term functional stabilization and prevents structural remodeling in Becker muscular dystrophy, with significant therapeutic divergence demonstrable within the first year of initiation. Deletion mutation profiling establishes clinically actionable risk trajectories: exon 45–48del represents an early-decline phenotype with therapeutic responsiveness, whereas exon 45–47del represents a persistent LV remodeling phenotype requiring intensified surveillance and multidrug regimens beyond current neurohormonal blockade. Genotype stratification provides an essential framework for precision cardiovascular management in BMD.

## Data Availability

The data that support the findings of this study are available from the corresponding author upon reasonable request. The data are not publicly available due to privacy or ethical restrictions.

## Correspondence

Correspondence to: Akinori Nakamura, MD, PhD

## Declarations

- Ethics Approval and Consent to Participate: This study was approved by the Central Research Ethics Committee of the National Center of Neurology and Psychiatry (NCNP) and institutional review boards of all participating institutions [10, 11]. Written informed consent (or IRB-approved opt-out consent) was obtained from all participants or legal guardians.
- Consent for Publication: Not applicable.
- Availability of Data and Materials: The datasets generated and analyzed during the current study are available from the corresponding author on reasonable request.
- Competing Interests: The authors declare that they have no competing interests.
- Funding: This research was supported by the Japan Agency for Medical Research and Development (AMED) under Grant Numbers JP17ek0109238, JP20ek0109489, and JP23ek0109678, and by an Intramural Research Grant for Neurological and Psychiatric Disorders from NCNP.
- Authors’ Contributions: All surviving authors contributed to study conceptualization, data collection, statistical analysis, manuscript drafting, and approved the final version of the manuscript. Dr. Madoka Mori-Yoshimura contributed substantially to study conceptualization and data collection prior to her passing.

## Acknowledgments

We thank Ms. Mikiko Shigemori, Ms. Maki Ohata, Ms. Mayumi Ishida, and Ms. Chieko Suzuki from the Office of Muscle Dystrophy Clinical Trial Network (MDCTN) for data management. We also express our gratitude to the patients and their families for their participation in the long-term clinical registry. We dedicate this work to the memory of our esteemed colleague and co-author, Dr. Madoka Mori-Yoshimura, whose invaluable contributions made this study possible.

## Nonstandard Abbreviations and Acronyms

ACE: Angiotensin-converting enzyme
ARB: Angiotensin II receptor blocker
BMD: Becker muscular dystrophy
CI: Confidence interval
DMD: Duchenne muscular dystrophy / Dystrophin gene
LGE: Late gadolinium enhancement
LMM: Linear mixed-effects model
LVDd: Left ventricular end-diastolic diameter
LVEF: Left ventricular ejection fraction
ARNI: Angiotensin receptor-neprilysin inhibitor
MRA: Mineralocorticoid receptor antagonist
SGLT2i: Sodium-glucose cotransporter 2 inhibitor

---

**Supplemental Figure S1.**
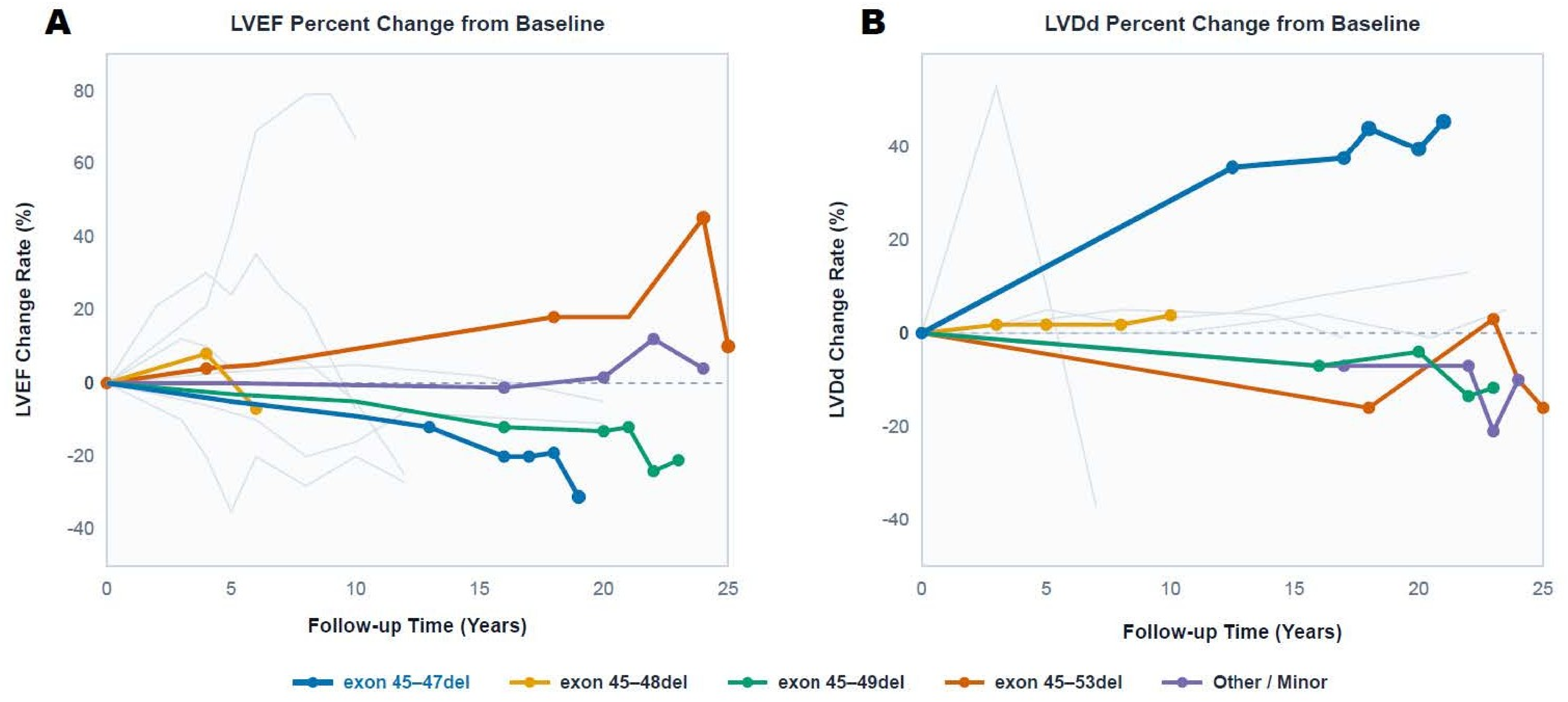
Individual longitudinal trajectories and long-term illustrative cases under cardioprotective therapy. Spider plots illustrating longitudinal changes in cardiac echocardiographic parameters in the cardioprotective therapy cohort (*n* = 61) followed up to 25 years. (**A**) Percent change from baseline in left ventricular ejection fraction (LVEF). (**B**) Percent change from baseline in left ventricular end-diastolic diameter (LVDd). Thin semi-transparent background lines represent raw individual trajectories of all 61 treated patients, demonstrating measurement frequency and between-patient variability across decades. Thick solid colored trajectories highlight representative illustrative long-term patients for each genetic subtype: exon 45–47del (blue), exon 45–48del (orange), exon 45–49del (green), exon 45–53del (red), and Other/Minor (purple). Horizontal dashed lines indicate the baseline reference level (0% change). While substantial individual variability exists, patients harboring exon 45–47del uniquely exhibit progressive geometric LV dilation (Panel B).

**Supplemental Table S1.** Pharmacological Regimens, Daily Maintenance Doses, and Vital Parameters in the Detailed Prescription Subset (*n* = 35)

| **Parameter** | **exon 45–47del (*n* = 8)** | **exon 45–48del (*n* = 8)** | **Other / Minor (*n* = 15)** | ***p* - value<br>(45–47del vs. 45–48del)** |
|---|---|---|---|---|
| **Beta-blocker, *n* (%)** | 6 (75.0%) | 7 (87.5%) | 11 (73.3%) | 1.000 |
| *Carvedilol daily dose, mean (range), mg* | 6.9 (1.0–10.0) | 7.8 (1.25–20.0) | 6.5 (1.25–10.0) | 0.741 |
| **RAS inhibitor (ACEI or ARB), *n* (%)** | 7 (87.5%) | 6 (75.0%) | 13 (86.7%) | 1.000 |
| *Enalapril daily dose range, mg* | 2.5–10.0 | 5.0–10.0 | 2.5–10.0 | — |
| **Dual therapy (RAS-i + Beta-blocker), *n* (%)** | 5 (62.5%) | 5 (62.5%) | 9 (60.0%) | 1.000 |
| **ARNI (Sacubitril/Valsartan), *n* (%)** | 1 (12.5%) | 0 (0.0%) | 0 (0.0%) | 1.000 |
| **MRA, *n* (%)** | 0 (0.0%) | 0 (0.0%) | 0 (0.0%) | 1.000 |
| **SGLT2i, *n* (%)** | 0 (0.0%) | 0 (0.0%) | 0 (0.0%) | 1.000 |
| **Diuretic, *n* (%)** | 2 (25.0%) | 2 (25.0%) | 6 (40.0%) | 1.000 |
| **Resting Heart Rate, mean ± SD, bpm** | 75.8 ± 17.8 | 69.6 ± 10.0 | 73.1 ± 9.6 | 0.405 |

Note: exon 45–49del [*n* = 2] and exon 45–53del [*n* = 2] both exhibited 100% beta-blocker prescription and mean heart rates of 69.5 bpm. Between-group comparisons conducted via Fisher's exact test and two-sample *t*-test. RAS, renin-angiotensin system; ACEI, angiotensin-converting enzyme inhibitor; ARB, angiotensin II receptor blocker; ARNI, angiotensin receptor-neprilysin inhibitor; MRA, mineralocorticoid receptor antagonist; SGLT2i, sodium-glucose cotransporter 2 inhibitor; SD, standard deviation

